# Evaluation of Automated Nucleic Acid Amplification Assays for Direct Detection of *Mycobacterium abscessus* and *Mycobacterium kansasii*: A Prospective Multicenter Study

**DOI:** 10.64898/2026.12.09.26370087

**Authors:** Yoshifumi Uwamino, Ryuto Kawanishi, Yuka Sasaki, Keita Takeda, Takeshi Kinjo, Isoko Owan, Haruko Saito, Hiroshi Kida, Eriko Morino, Jin Takasaki, Taku Nakagawa, Yuta Hayashi, Mikio Takamori, Shuichi Matsuda, Kozo Morimoto, Keiji Fujiwara, Satoshi Konno, Sho Nakakubo, Yu Kurahara, Akihiro Ito, Yuriko Igarashi, Naoki Hasegawa, Satoshi Mitarai, Ho Namkoong

**Affiliations:** Department of Laboratory Medicine, Keio University School of Medicine, Tokyo, Japan; Department of Infectious Diseases, Keio University School of Medicine, Tokyo, Japan; Tosoh Corporation, Tokyo, Japan; Center for Pulmonary Diseases, NHO Tokyo National Hospital, Kiyose, Tokyo, Japan; Department of Microbiology, Graduate School of Medicine, University of the Ryukyus, Ginowan, Okinawa, Japan; Division of Pulmonary Medicine, NHO Okinawa Hospital, Ginowan, Okinawa, Japan; Department of Clinical Laboratory, NHO Osaka Toneyama Medical Center, Toyonaka, Osaka, Japan; Department of Respiratory Medicine, NHO Osaka Toneyama Medical Center, Toyonaka, Osaka, Japan; Department of Respiratory Medicine, National Center of Global Health and Medicine, Japan Institute of Health Security, Tokyo, Japan; Department of Respiratory Medicine, NHO Higashinagoya National Hospital, Nagoya, Aichi, Japan; Department of Respiratory Medicine and Medical Oncology, Tokyo Metropolitan Tama Medical Center, Fuchu, Tokyo, Japan; Respiratory Disease Center, Fukujuji Hospital, Japan Anti-Tuberculosis Association, Kiyose, Tokyo, Japan; Department of Respiratory Medicine, Faculty of Medicine, Hokkaido University, Sapporo, Hokkaido, Japan; Clinical Research Center, NHO Kinki Chuo Chest Medical Center, Sakai, Osaka, Japan; Department of Respiratory Medicine, Ohara Healthcare Foundation, Kurashiki Central Hospital, Kurashiki, Okayama, Japan; Department of Mycobacterium Reference and Research, the Research Institute of Tuberculosis, Japan Anti-Tuberculosis Association, Kiyose, Tokyo, Japan

**Author notes:** Corresponding author: Yoshifumi Uwamino, MD, PhD, Department of Laboratory Medicine, Keio University School of Medicine, Shinjuku, Japan.

**Keywords:** *Mycobacterium abscessus*, *Mycobacterium kansasii*, transcription reverse-transcription concerted reaction, nucleic acid amplification test, rapid molecular diagnosis

## Abstract

Rapid identification of *Mycobacterium abscessus* and *Mycobacterium kansasii* may facilitate the clinical management of nontuberculous mycobacterial disease. We prospectively evaluated two newly developed transcription reverse-transcription concerted reaction (TRC) assays for direct detection of *M. abscessus* and *M. kansasii* using the automated TRCReady-80 platform. A total of 122 clinical specimens were collected from 12 hospitals across Japan. Assay results were compared with culture-based reference identification, including whole-genome sequencing for *M. abscessus* subspecies identification. *M. abscessus* was recovered from 36 specimens (19 *M. abscessus* subsp. *abscessus* and 17 *M. abscessus* subsp. *massiliense*), and *M. kansasii* was recovered from 10 specimens. For direct testing, positive percent agreement was 88.9% for *M. abscessus* detection, 100% for *M. abscessus* subsp. *massiliense* identification, and 100% for *M. kansasii* detection, with corresponding negative percent agreements of 95.3%, 96.2%, and 99.1%, respectively. Overall agreement was 93.4%, 96.7%, and 99.2%, respectively. Testing of culture broths yielded overall agreement of 100%, 100%, and 98.3%, respectively. Among 30 unique *M. abscessus* isolates, macrolide susceptibility inferred solely from TRC-based subspecies identification agreed with phenotypic clarithromycin susceptibility in 26 (86.7%). Although subspecies identification alone cannot replace macrolide susceptibility testing, these findings demonstrate that the automated TRC assays provide rapid identification of clinically important nontuberculous mycobacteria directly from clinical specimens.

**Importance:** Rapid identification of nontuberculous mycobacteria is important for the clinical management of pulmonary infections, but conventional culture-based identification often requires several weeks. In particular, differentiation of *Mycobacterium abscessus* subspecies is clinically relevant because their macrolide susceptibility patterns differ substantially. This prospective multicenter study evaluated newly developed automated molecular assays for the direct detection of *M. abscessus* and *Mycobacterium kansasii* from clinical specimens. The assays demonstrated high agreement with culture-based identification and enabled differentiation of *M. abscessus* subsp. *massiliense* from other subspecies. These findings suggest that automated molecular testing may provide clinically useful species- and subspecies-level information before culture results become available. Although molecular identification cannot replace culture and antimicrobial susceptibility testing, it may complement conventional diagnostic workflows and support earlier clinical assessment of patients with suspected nontuberculous mycobacterial disease.

## Introduction

Nontuberculous mycobacterial pulmonary disease (NTM-PD) is a chronic respiratory infection that may follow a progressive course and has become an increasing public health concern worldwide (1, 2). The diagnosis of NTM-PD requires microbiological evidence in addition to compatible clinical and radiological findings (3). Although culture remains the cornerstone of microbiological diagnosis and species identification, conventional culture-based testing may require several weeks to yield definitive results. Rapid identification of the causative mycobacterial species may therefore provide useful information for early clinical assessment and guide subsequent microbiological investigations. Because acid-fast bacilli (AFB) smear microscopy cannot differentiate mycobacterial species, nucleic acid amplification tests (NAATs) that directly detect specific mycobacteria in clinical specimens represent an important approach to rapid adjunctive diagnosis, although NAATs are not currently included in the microbiological diagnostic criteria for NTM-PD (3).

The incidence of NTM-PD has increased in many countries, including Japan, with *Mycobacterium avium* complex (MAC) accounting for the majority of cases (1, 2, 4). However, non-MAC species, particularly *Mycobacterium abscessus* (MAB) and *Mycobacterium kansasii* (MKS), are also clinically important. In Japan, MAB is the second most common cause of NTM-PD after MAC (4). Treatment of MAB pulmonary disease differs substantially from that of MAC pulmonary disease, and subspecies identification and assessment of macrolide susceptibility are particularly important because inducible macrolide resistance is associated with *erm*(41) and differs among MAB subspecies (3, 5). In contrast, MKS is less frequently isolated but has relatively high pathogenic potential among NTM species; current ATS/ERS/ESCMID/IDSA guidelines note that, in an appropriate clinical and radiological context, even a single positive culture may provide sufficient evidence to initiate treatment (3). Thus, rapid species-specific detection of MAB and MKS may provide clinically relevant information despite their differing epidemiological and clinical characteristics.

Molecular methods for the direct detection and identification of MAB and other clinically important NTM from respiratory specimens have been developed, including assays capable of MAB subspecies identification and differentiation of MKS (6, 7). However, options for their rapid direct detection from clinical specimens using automated nucleic acid amplification platforms remain limited. Assays requiring multiple manual procedures may be difficult to perform on demand in routine clinical laboratories, potentially limiting their usefulness for rapid diagnosis. Automated platforms that integrate nucleic acid purification, amplification, and detection after specimen pretreatment may facilitate rapid molecular testing in routine clinical practice.

The TRCReady-80 (Tosoh Corporation, Tokyo, Japan) is an automated nucleic acid amplification platform based on transcription reverse-transcription concerted reaction (TRC) technology. TRC technology was initially evaluated for rapid direct detection of *M. tuberculosis* complex from respiratory specimens using an automated system (8), and a subsequent clinical evaluation of TRCReady MTB demonstrated the feasibility of the automated TRC platform for routine testing of respiratory specimens (9). Two new assays for the TRCReady-80 platform, the TRCReady MABC assay (Tosoh Corporation, Tokyo, Japan; hereafter referred to as the MAB assay) and an assay targeting MKS (the MKS assay), have been developed for the direct detection of MAB and MKS, respectively, from clinical specimens. In this prospective multicenter study, we evaluated the diagnostic performance of these assays for the direct detection of MAB and MKS in clinical specimens.

## Materials and Methods

### Study design and participants

This prospective multicenter study was conducted at 12 hospitals providing care for patients with mycobacterial diseases across six geographic regions of Japan: Hokkaido, Kanto, Chubu, Kansai, Chugoku, and Okinawa. Participating institutions included Hokkaido University Hospital (Sapporo) in Hokkaido; Keio University Hospital (Shinjuku, Tokyo), Center Hospital of the National Center for Global Health and Medicine (Shinjuku, Tokyo), NHO Tokyo National Hospital (Kiyose, Tokyo), Fukujuji Hospital (Kiyose, Tokyo), and Tokyo Metropolitan Tama Medical Center (Fuchu, Tokyo) in Kanto; NHO Higashinagoya National Hospital (Nagoya) in Chubu; NHO Osaka Toneyama Medical Center (Toyonaka, Osaka) and NHO Kinki-Chuo Chest Medical Center (Sakai, Osaka) in Kansai; Kurashiki Central Hospital (Kurashiki, Okayama) in Chugoku; and University of the Ryukyus Hospital and NHO Okinawa Hospital (Ginowan, Okinawa) in Okinawa.

Between September 2024 and May 2026, patients with suspected or previously diagnosed nontuberculous mycobacterial (NTM) disease, particularly disease caused by MAB or MKS, were prospectively enrolled after providing informed consent. Up to two specimens collected at different time points were permitted from each participant.

The study was conducted in accordance with the Declaration of Helsinki and applicable Japanese regulations and was approved by the Ethics Committee of Keio University School of Medicine (approval no. 20231177). Written informed consent was obtained from all participants.

### Specimen collection and processing

Study specimens consisted of newly collected sputum and residual specimens obtained for routine clinical testing, including N-acetyl-L-cysteine (NALC)-processed sputum, bronchoalveolar or bronchial lavage fluid, and pleural fluid. All specimens were transported to the central study laboratory. Specimens that had not previously undergone NALC processing were processed at the central laboratory.

Each processed specimen was divided into two aliquots. One aliquot was used for mycobacterial culture and reference identification, and the other was used for direct testing with the MAB assay and the MKS assay.

### Mycobacterial culture and reference identification

Specimens were inoculated into Mycobacteria Growth Indicator Tubes (MGIT; Becton Dickinson, Sparks, MD, USA) and incubated using the BACTEC MGIT 960 system for up to 6 weeks. Positive cultures were identified by matrix-assisted laser desorption/ionization time-of-flight mass spectrometry (MALDI-TOF MS). When morphologically distinct colonies were present, each colony type was identified separately.

Isolates identified as MAB were subjected to whole-genome sequencing (WGS). Genomic DNA was extracted from cultured isolates and sequenced using either the NextSeq 550 or NextSeq 1000 platform (Illumina, San Diego, CA, USA). Sequence data were analyzed using SPAdes v3.15.0 (10), ReferenceSeeker v1.8.0 (11), and FastANI v1.34 (12) to determine MAB subspecies. Isolates were classified as *M. abscessus* subsp. *abscessus* (ABS), *M. abscessus* subsp. *bolletii* (BOL), or *M. abscessus* subsp. *massiliense* (MAS).

Culture followed by MALDI-TOF MS species identification, with WGS-based subspecies identification for MAB isolates, served as the reference method.

### TRC assays

For direct molecular testing, specimens were lysed using EXTRAGEN ZR (Tosoh Corporation, Tokyo, Japan), followed by nucleic acid extraction using the TRCR Purification kit (Tosoh Corporation, Tokyo, Japan). Extracted nucleic acids were tested using the TRCReady MABC assay (Tosoh Corporation, Tokyo, Japan) and the MKS assay on the TRCReady-80 automated nucleic acid amplification platform (Tosoh Corporation, Tokyo, Japan).

Both assays are based on the transcription reverse-transcription concerted reaction (TRC) (13), an isothermal RNA amplification method that combines transcription and reverse transcription with real-time fluorescence detection using sequence-specific fluorescent probes. The assays target selected regions of the 16S or 23S rRNA.

The MAB assay simultaneously detects MAB and differentiates MAS from the other MAB subspecies. The amplified region contains both MAB-specific and MAS-specific sequences. One fluorescent probe targets a sequence common to MAB, whereas a second probe targets a MAS-specific sequence. Specimens in which the MAS-specific signal was detected were interpreted as MAS positive, whereas specimens in which only the MAB-specific signal was detected were interpreted as ABS/BOL positive.

The MKS assay detects a species-specific sequence within ribosomal RNA.

For both assays, results were considered invalid when neither the target signal nor the internal control signal was detected.

For culture-positive specimens, MGIT culture broth was additionally subjected to nucleic acid extraction using EXTRAGEN ZR followed by the TRCR Purification kit, and the extracted nucleic acids were tested with both TRC assays.

### Macrolide resistance genotyping and phenotypic susceptibility testing

For culture-positive MAB isolates, WGS data were analyzed for genetic determinants associated with macrolide resistance. The *erm*(41) gene was assessed for the presence of a full-length sequence and the T28C sequevar, and the *rrl* gene was examined for mutations associated with acquired macrolide resistance. These analyses were performed using GENETYX-NGS version 7.0.0 (GENETYX Corporation, Tokyo, Japan). Isolates harboring a full-length *erm(41)* gene without the T28C sequevar and/or an *rrl* resistance-associated mutation were classified as having a macrolide-resistant genotype. Isolates without either feature were classified as having a macrolide-susceptible genotype.

Phenotypic macrolide susceptibility was determined using BrothMIC RGM (Kyokuto Pharmaceutical Industrial Co., Ltd., Tokyo, Japan). Clarithromycin MICs were assessed after 14 days of incubation and interpreted according to Clinical and Laboratory Standards Institute (CLSI) M24 (3^rd^ ed.) criteria to account for inducible macrolide resistance. For participants with MAB recovered from two study specimens, only the first culture-positive isolate was included in the genotype and phenotype analyses.

### Statistical analysis

The performance of the MAB assay and the MKS assay was evaluated using positive percent agreement (PPA), negative percent agreement (NPA), overall agreement, and Cohen’s kappa coefficient, with culture-based identification serving as the reference method. PPA, NPA, and overall agreement were reported with 95% confidence intervals (CIs) calculated using the Wilson method, and Cohen’s kappa coefficients were reported with asymptotic 95% CIs. Non-evaluable TRC results were excluded from the corresponding analyses.

For MAB detection, specimens identified as MAB by the reference method were considered reference positive, and TRC results classified as ABS/BOL or MAS were considered test positive. For MAS identification, MAS was considered positive and all non-MAS specimens were considered negative. For MKS detection, specimens in which MKS was identified by the reference method were considered reference positive. Performance was evaluated separately for direct testing of clinical specimens and testing of culture broths.

All statistical analyses were performed using R v4.6.0 (R Foundation for Statistical Computing, Vienna, Austria).

## Results

### Study specimens and reference identification

A total of 122 clinical specimens were included in the study. The characteristics of the specimens and culture-based reference identification results are summarized in Table 1. Although the number of specimens varied among participating institutions, multiple specimens were enrolled from each of the 12 institutions. Specimens from the Kanto region accounted for the largest proportion (68/122, 55.7%), followed by those from Okinawa (22/122, 18.0%); specimens were included from all six geographic regions of Japan represented in the study, from Hokkaido to Okinawa. Sputum was the predominant specimen type (113/122, 92.6%), while seven bronchial lavage specimens and two pleural fluid specimens were also included.

**Table 1.** Characteristics of clinical specimens and reference identification results (n = 122)

| Characteristic | Category | n (%) |
|---|---|---|
| Institution | Keio University Hospital | 26 (21.3) |
|  | NHO Tokyo National Hospital | 18 (14.8) |
|  | University of the Ryukyus Hospital | 12 (9.8) |
|  | NHO Okinawa Hospital | 10 (8.2) |
|  | NHO Osaka Toneyama Medical Center | 10 (8.2) |
|  | Center Hospital of the National Center for Global Health and Medicine | 9 (7.4) |
|  | NHO Higashinagoya National Hospital | 8 (6.6) |
|  | Tokyo Metropolitan Tama Medical Center | 8 (6.6) |
|  | Fukujuji Hospital, Japan Anti-Tuberculosis Association | 7 (5.7) |
|  | Hokkaido University Hospital | 6 (4.9) |
|  | NHO Kinki-Chuo Chest Medical Center | 5 (4.1) |
|  | Kurashiki Central Hospital | 3 (2.5) |
| Region | Hokkaido | 6 (4.9) |
|  | Kanto | 68 (55.7) |
|  | Chubu | 8 (6.6) |
|  | Kansai | 15 (12.3) |
|  | Chugoku | 3 (2.5) |
|  | Okinawa | 22 (18.0) |
| Sample type | Sputum | 113 (92.6) |
|  | Bronchial lavage | 7 (5.7) |
|  | Pleural fluid | 2 (1.6) |
| Reference identification | *M. abscessus* subsp. *abscessus* | 19 (15.6) |
|  | *M. abscessus* subsp. *massiliense* | 17 (13.9) |
|  | *M. kansasii* | 9 (7.4) |
|  | *M. intracellulare* | 7 (5.7) |
|  | *M. avium* | 6 (4.9) |
|  | *M. kansasii* and *M. avium* | 1 (0.8) |
|  | *M. paragordonae* | 1 (0.8) |
|  | Culture negative | 62 (50.8) |

Data are presented as number (%). Reference identification was based on mycobacterial culture followed by species identification using MALDI-TOF MS and, for *Mycobacterium abscessus* isolates, subspecies identification by whole-genome sequencing.

Mycobacterial culture was positive for 60 specimens (49.2%). MAB was recovered from 36 specimens, comprising 19 ABS and 17 MAS isolates; no BOL was identified. MKS was recovered as the sole mycobacterial species from nine specimens and together with *M. avium* from one specimen, resulting in a total of 10 MKS-positive specimens. Other isolates included *M. intracellulare* (n = 7), *M. avium* (n = 6), and *M. paragordonae* (n = 1). The remaining 62 specimens (50.8%) were culture negative.

### Performance of the MAB assay

The results of the MAB assay are shown in Figure 1. Among the 19 specimens identified as ABS by the reference method, 15 were classified as ABS/BOL by direct TRC testing, whereas four yielded negative results. All 17 specimens identified as MAS by the reference method were correctly classified as MAS by direct TRC testing. However, four specimens without MAB recovery by culture were classified as MAS by direct TRC testing.

**Figure 1.**
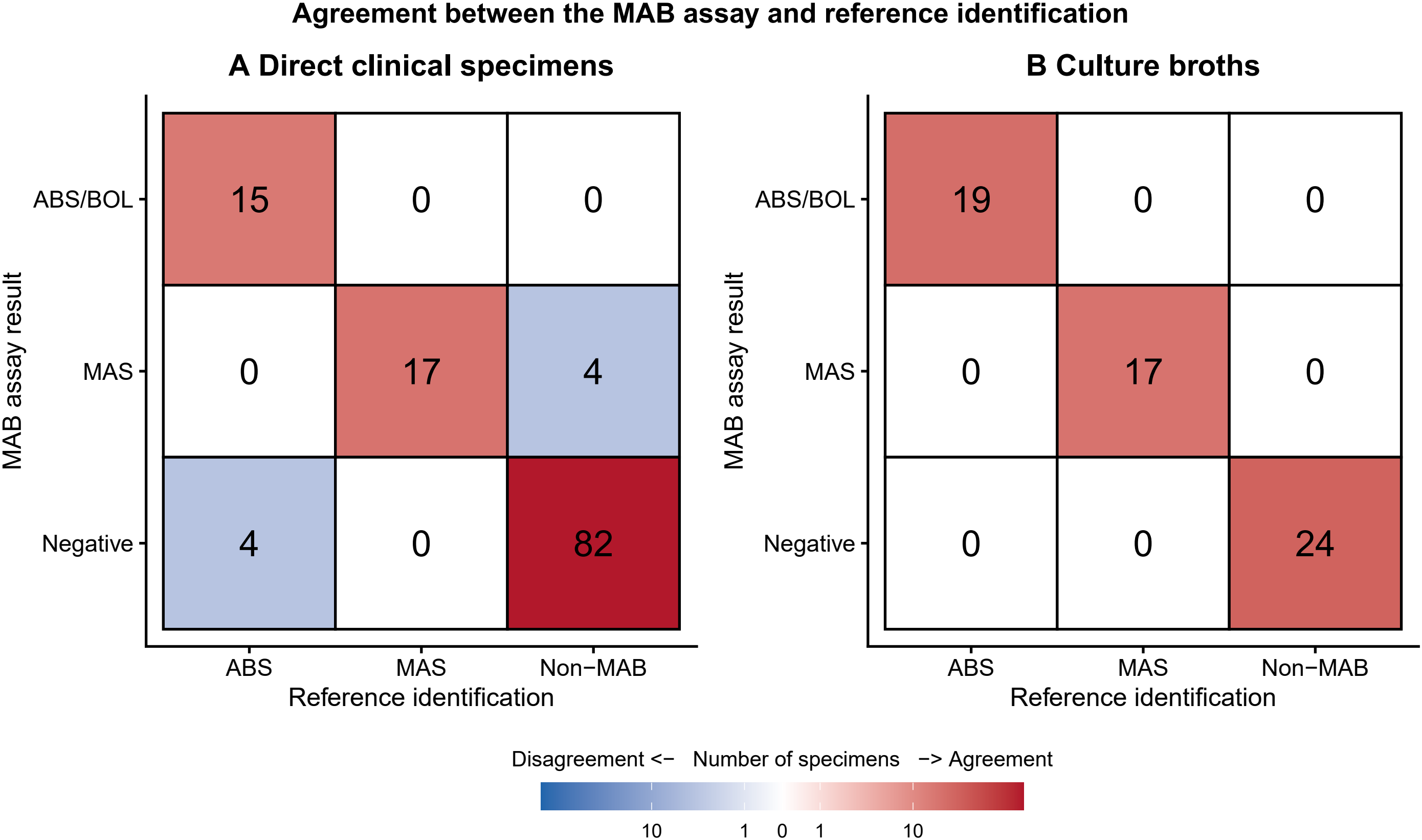
Agreement between the MAB assay and reference identification. Agreement between the MAB assay results and reference identification for (A) direct testing of clinical specimens (n = 122) and (B) testing of culture broths (n = 60). Columns indicate reference identification, and rows indicate TRC results. Numbers within cells indicate the number of specimens. Cell color represents the number of concordant or discordant specimens, with red indicating agreement and blue indicating disagreement. ABS, *Mycobacterium abscessus* subsp. *abscessus*; BOL, *M. abscessus* subsp. *bolletii*; MAS, *M. abscessus* subsp. *massiliense*; MAB, *M. abscessus*.

When TRC testing was performed using culture broth, complete agreement with the reference identification was observed: all 19 ABS isolates were classified as ABS/BOL, all 17 MAS isolates were classified as MAS, and all 24 non-MAB cultures were negative by TRC.

### Performance of the MKS assay

The results of the MKS assay are shown in Figure 2. Eleven specimens tested positive for MKS by direct TRC testing. Of these, 10 were concordant with the reference identification, whereas one specimen was identified as *M. avium* alone by the culture-based reference method. No reference-positive MKS specimen yielded a negative direct TRC result.

**Figure 2.**
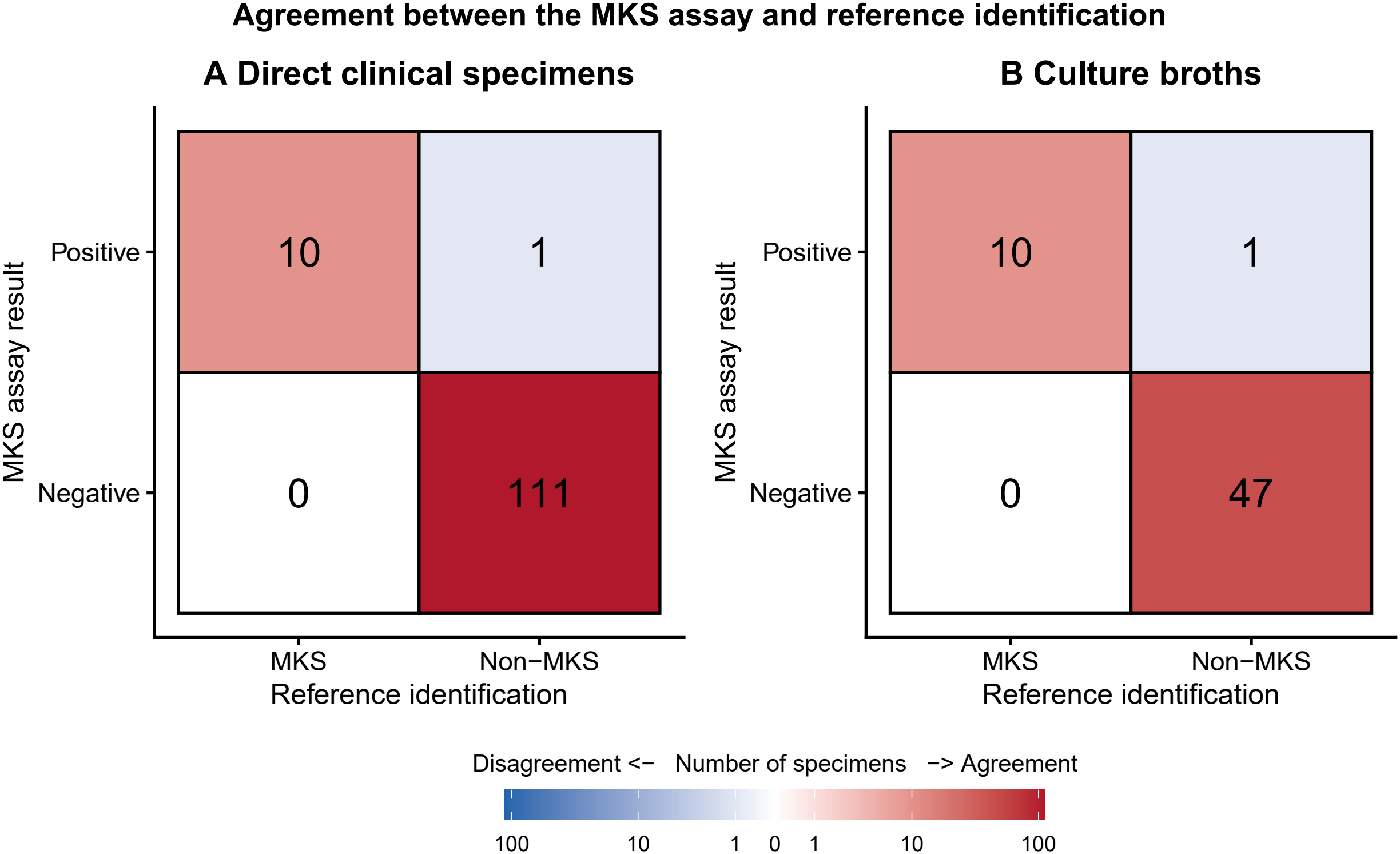
Agreement between the MKS assay and reference identification. Agreement between the MKS assay results and reference identification for (A) direct testing of clinical specimens (n = 122) and (B) testing of culture broths (n = 58). Two culture-broth samples yielded neither a target nor an internal-control signal and were considered non-evaluable; these samples were excluded from panel B. Columns indicate reference identification, and rows indicate TRC results. Numbers within cells indicate the number of specimens. Cell color represents the number of concordant or discordant specimens, with red indicating agreement and blue indicating disagreement. MKS, *Mycobacterium kansasii*; TRC, transcription reverse-transcription concerted reaction.

Similarly, 11 culture-broth samples were positive by TRC, including all 10 samples in which MKS was identified by the reference method and one sample in which only *M. avium* was identified. Two culture-broth samples yielded neither a target nor an internal-control signal and were therefore considered non-evaluable and excluded from the corresponding analysis, leaving 58 evaluable culture-broth samples.

### Diagnostic performance of the TRC assays

The diagnostic performance of the two TRC assays is summarized in Table 2. For direct testing of clinical specimens, the overall agreement was 93.4% (95% CI, 87.6–96.6%) for MAB detection, 96.7% (95% CI, 91.9–98.7%) for MAS identification, and 99.2% (95% CI, 95.5–99.9%) for MKS detection. The corresponding PPA values were 88.9%, 100.0%, and 100.0%, respectively, and the NPA values were 95.3%, 96.2%, and 99.1%, respectively.

**Table 2.** Performance of the TRC assays compared with reference identification.

| Target | Specimen | N | PPA | NPA | Overall agreement | Cohen's kappa |
|---|---|---|---|---|---|---|
| MAB | Direct clinical specimen | 122 | 88.9%<br>(74.7–95.6) | 95.3%<br>(88.6–98.2) | 93.4%<br>(87.6–96.6) | 0.842<br>(0.737–0.948) |
|  | Culture broth | 60 | 100%<br>(90.4–100) | 100%<br>(86.2–100) | 100%<br>(94.0–100) | 1.000<br>(1.000–1.000) |
| MAS | Direct clinical specimen | 122 | 100%<br>(81.6–100) | 96.2%<br>(90.6–98.5) | 96.7%<br>(91.9–98.7) | 0.876<br>(0.756–0.995) |
|  | Culture broth | 60 | 100%<br>(81.6–100) | 100%<br>(91.8–100.0) | 100%<br>(94.0–100) | 1.000<br>(1.000–1.000) |
| MKS | Direct clinical specimen | 122 | 100%<br>(72.2–100) | 99.1%<br>(95.1–99.8) | 99.2%<br>(95.5–99.9) | 0.948<br>(0.846–1.000) |
|  | Culture broth | 58 | 100%<br>(72.2–100) | 97.9%<br>(89.1–99.6) | 98.3%<br>(90.9–99.7) | 0.942<br>(0.829–1.000) |

PPA, NPA, and overall agreement are presented with 95% confidence intervals calculated using the Wilson method. Cohen’s kappa coefficients are presented with asymptotic 95% confidence intervals. For MAS identification, MAS was considered positive and all non-MAS specimens were considered negative. Non-evaluable TRC results were excluded from the corresponding analysis.
Abbreviations: MAB, *M. abscessus*; MAS, *M. abscessus* subsp. *massiliense;* MKS, *M. kansasii;* NPA, negative percent agreement; PPA, positive percent agreement; TRC, transcription reverse-transcription concerted reaction.

For testing of culture broths, overall agreement was 100.0% for both MAB detection and MAS identification and 98.3% for MKS detection. Cohen’s kappa coefficients were >0.8 for all comparisons, ranging from 0.842 to 1.000, indicating a high level of agreement between the TRC assays and the reference method.

### Macrolide resistance genotype and phenotype in MAB isolates

The relationships among MAB subspecies identification, macrolide resistance-associated genotypes, and phenotypic clarithromycin susceptibility are shown in Table 3. When MAB was recovered from two specimens from the same participant, only the first culture-positive isolate was included, resulting in 30 unique MAB isolates for this analysis.

**Table 3.** Relationship between *M. abscessus* subspecies identification, macrolide resistance-associated genotypes, and phenotypic clarithromycin susceptibility.

|  | **Identification** |  | **Resistance-associated genotype** |  |  |  | **Phenotypic susceptibility** |  | **Concordance** |  |
| Region | Culture-based | **TRC-based** | ***erm*(41) status** | **T28C sequevar** | **rrl mutation** | **Genotype-based prediction** | **MIC of clarithromycin (µg/mL)** | **Phenotypic susceptibility** | **Genotype–phenotype concordance** | **Identification–phenotype concordance** |
|---|---|---|---|---|---|---|---|---|---|---|
| Hokkaido | MAS | MAS | truncated | - | - | Susceptible | 0.25 | Susceptible | + | + |
| Hokkaido | MAS | MAS | truncated | - | - | Susceptible | 0.125 | Susceptible | + | + |
| Kanto | ABS | ABS/BOL | full-length | - | - | Resistant | >64 | Resistant | + | + |
| Kanto | ABS | ABS/BOL | full-length | - | - | Resistant | >64 | Resistant | + | + |
| Kanto | ABS | ABS/BOL | full-length | - | - | Resistant | >64 | Resistant | + | + |
| Kanto | ABS | ABS/BOL | full-length | + | - | Susceptible | 0.5 | Susceptible | + | - |
| Kanto | ABS | ABS/BOL | full-length | - | - | Resistant | >64 | Resistant | + | + |
| Kanto | ABS | ABS/BOL | full-length | - | - | Resistant | >64 | Resistant | + | + |
| Kanto | ABS | ABS/BOL | full-length | - | - | Resistant | >64 | Resistant | + | + |
| Kanto | MAS | MAS | truncated | - | + (A2059G) | Resistant | >64 | Resistant | + | - |
| Kanto | MAS | MAS | truncated | - | - | Susceptible | 0.125 | Susceptible | + | + |
| Kanto | ABS | ABS/BOL | full-length | - | - | Resistant | >64 | Resistant | + | + |
| Kanto | ABS | ABS/BOL | full-length | - | - | Resistant | >64 | Resistant | + | + |
| Kanto | MAS | MAS | truncated | - | + (A2059G) | Resistant | >64 | Resistant | + | - |
| Kanto | ABS | ABS/BOL | full-length | - | - | Resistant | >64 | Resistant | + | + |
| Kanto | ABS | ABS/BOL | full-length | - | - | Resistant | >64 | Resistant | + | + |
| Kanto | MAS | MAS | truncated | - | - | Susceptible | 8 | Resistant | - | - |
| Kanto | ABS | ABS/BOL | full-length | - | - | Resistant | >64 | Resistant | + | + |
| Kanto | ABS | ABS/BOL | full-length | - | - | Resistant | >64 | Resistant | + | + |
| Kanto | MAS | MAS | truncated | - | - | Susceptible | 0.25 | Susceptible | + | + |
| Kanto | MAS | MAS | truncated | - | - | Susceptible | 0.5 | Susceptible | + | + |
| Kansai | MAS | MAS | truncated | - | - | Susceptible | 0.125 | Susceptible | + | + |
| Kansai | MAS | MAS | truncated | - | - | Susceptible | ≤0.06 | Susceptible | + | + |
| Kansai | MAS | MAS | truncated | - | - | Susceptible | 0.5 | Susceptible | + | + |
| Chugoku | ABS | ABS/BOL | full-length | - | - | Resistant | >64 | Resistant | + | + |
| Chugoku | ABS | ABS/BOL | full-length | - | - | Resistant | >64 | Resistant | + | + |
| Okinawa | ABS | ABS/BOL | full-length | - | - | Resistant | >64 | Resistant | + | + |
| Okinawa | MAS | MAS | truncated | - | - | Susceptible | 0.25 | Susceptible | + | + |
| Okinawa | ABS | ABS/BOL | full-length | - | - | Resistant | >64 | Resistant | + | + |
| Okinawa | MAS | MAS | truncated | - | - | Susceptible | 0.125 | Susceptible | + | + |

Only the first culture-positive isolate was included for participants from whom *M. abscessus* was recovered from two study specimens. Genotype-based macrolide resistance was defined by the presence of a full-length *erm*(41) gene without the T28C sequevar and/or a *rrl* resistance-associated mutation. Phenotypic clarithromycin susceptibility was determined after 14 days of incubation according to CLSI criteria. TRC-based subspecies identification was performed using culture broths.
Abbreviations: ABS, *Mycobacterium abscessus* subsp. *abscessus*; BOL, *M. abscessus* subsp. *bolletii*; MAS, *M. abscessus* subsp. *massiliense*; MIC, minimum inhibitory concentration; TRC, transcription reverse-transcription concerted reaction.

The *erm*(41) gene was full-length in all ABS isolates and truncated in all MAS isolates, consistent with subspecies identification. The T28C sequevar was detected in one ABS isolate. Two MAS isolates harbored an *rrl* mutation; both had an A2059G substitution.

Most phenotypically resistant isolates had clarithromycin MICs >64 µg/mL. One additional isolate was classified as resistant with an MIC of 8 µg/mL. Genotype-based prediction of macrolide susceptibility was concordant with the phenotypic susceptibility result in all isolates except the isolate with a clarithromycin MIC of 8 µg/mL.

When macrolide susceptibility was inferred solely from TRC-based subspecies identification—that is, MAS was predicted to be macrolide susceptible and ABS/BOL to be macrolide resistant—the inferred susceptibility was concordant with the phenotypic result in 26 of 30 isolates (86.7%). The four discordant isolates comprised one MAS isolate with a clarithromycin MIC of 8 µg/mL, one ABS isolate harboring the *erm*(41) T28C sequevar, and two MAS isolates harboring *rrl* mutations.

## Discussion

In this prospective multicenter study conducted across Japan, the newly developed TRC assays showed high agreement with culture-based reference identification for the direct detection of MAB and MKS from clinical specimens, including subspecies identification of MAB. Molecular assays for direct identification of MAB and other NTM from respiratory specimens have previously been reported, including real-time PCR methods capable of identifying MAB subspecies and MKS (6, 7). In addition, TRC technology has previously been applied to the rapid detection of *M. tuberculosis* directly from respiratory specimens (8, 9). The present study extends these approaches by prospectively evaluating the MAB assay and MKS assay on an automated TRC platform across 12 institutions in Japan.

The TRC workflow requires several manual specimen-preparation steps, including mechanical disruption, heating, and centrifugation, followed by automated nucleic acid purification, amplification, and detection on the TRCReady-80, with an assay reaction time of approximately 40 min. Although turnaround time was not formally evaluated in this study, the assay can provide species-level information well before conventional culture-based identification, and its automated post-pretreatment workflow may facilitate use in routine clinical laboratories by limiting the need for manual intervention. Thus, while TRC cannot replace mycobacterial culture and susceptibility testing, it may provide clinically useful information while these results are pending.

Discordant results also provided insight into the performance of the assays. Four ABS-positive specimens were negative by direct TRC testing but became positive when the corresponding culture broths were tested, suggesting that low organism burden may limit direct detection. Conversely, four specimens were MAS-positive by direct TRC despite negative MAB results by the study reference culture. In one of these, routine testing of the same original specimen yielded *M. avium* by PCR but MAB alone by culture, suggesting that the apparent false-positive TRC result may have reflected the actual presence of MAB. Similarly, the single apparent false-positive MKS result occurred in a specimen from which both *M. avium* and MKS had been recovered by routine culture. These findings suggest that sampling variability and differential recovery of organisms between aliquots may have contributed to at least some discordant results.

MAB subspecies identification may also provide early information regarding macrolide susceptibility. MAS typically carries a truncated *erm*(41) gene, whereas ABS and BOL generally carry a full-length *erm*(41) associated with inducible resistance; however, *erm*(41) T28C sequevar and acquired *rrl* mutations can alter this relationship (5, 14). In our study, susceptibility inferred solely from subspecies identification was concordant with phenotypic clarithromycin susceptibility in 26 of 30 isolates (86.7%). The discordant isolates included one ABS isolate with T28C, two MAS isolates with *rrl* mutations, and one MAS isolate with phenotypic resistance unexplained by the resistance determinants examined. Thus, although TRC-based subspecies identification cannot replace resistance genotyping or phenotypic susceptibility testing, it may provide useful preliminary information regarding macrolide susceptibility.

This study has several limitations. First, the study population was enriched for patients with suspected or previously diagnosed NTM disease, particularly disease caused by MAB or MKS, resulting in a relatively high culture positivity rate (49.2%). Consequently, the observed PPA and NPA may not be directly generalizable to unselected populations undergoing routine mycobacterial testing. Second, the number of MKS-positive specimens was relatively small, although direct molecular detection of MKS has also been evaluated in only limited numbers of positive clinical specimens in previous studies (15). Furthermore, no BOL isolates were identified, precluding direct evaluation of assay performance for this subspecies. Third, hands-on time and overall turnaround time were not formally evaluated. Finally, because NAAT results alone do not fulfill the microbiological diagnostic criteria for NTM-PD, the clinical impact of earlier species identification could not be assessed. Future real-world studies should evaluate whether rapid TRC results influence diagnostic and therapeutic decision-making.

In conclusion, the TRC assays showed high agreement with culture-based reference identification for the direct detection of MAB and MKS in this prospective multicenter study. Rapid species- and subspecies-level identification may provide useful information for clinical decision-making while awaiting definitive culture and susceptibility results.

## Data Availability

All data produced in the present study are available upon reasonable request to the authors

## Acknowledgements

The authors would like to thank Rika Inose (Clinical Laboratory, Keio University Hospital), Ayumi Nagayama (Division of Clinical Research, NHO Okinawa Hospital), Yoshie Kobayashi (Fukujuji Hospital, Japan Anti-Tuberculosis Association), Masami Kurokawa (Microbiology Laboratory, National Center of Global Health and Medicine, Japan Institute of Health Security), Atsushi Izumi (Department of Clinical Laboratory, NHO Higashinagoya National Hospital) and Sachi Inoue (Department of Respiratory Medicine, National Center of Global Health and Medicine, Japan Institute of Health Security) for their valuable assistance with specimen collection and study coordination.

## Declaration of Generative AI and AI-assisted Technologies in the Writing Process

During the preparation of this manuscript, the authors used ChatGPT (OpenAI, San Francisco, CA, USA) to assist with improving the English language, refining the structure of the manuscript, and enhancing the clarity of scientific writing. The authors critically reviewed and edited all AI-generated content and take full responsibility for the final version of the manuscript.

